# Cost Analysis of a Cross-border Teleradiology Solution from the Provider’s Perspective: Evidence from a Tertiary Hospital in a Low-Income Setting

**DOI:** 10.64898/2026.12.17.26370757

**Authors:** Pemphero Norah Mphamba, Marlen Stacey Chawani, Khetwayo Sibale, Elizabeth Joekes, Lucky Gift Ngwira

## Abstract

**Background:** Severe radiologist shortages in low-income settings restrict access to diagnostic imaging and delay reporting. Teleradiology enables remote specialist interpretation; however, evidence regarding its economic implications in these contexts remains limited. This compares the cost of a pilot cross-border, volunteer-based teleradiology service with standard in-house computed tomography (CT) scan reporting at Queen Elizabeth Central Hospital (QECH), a tertiary facility in Malawi.

**Methods:** We conducted a retrospective cost analysis for 2023 from both service providers’ perspectives, using a hybrid costing approach. We allocated utility costs using a top-down method, while the bottom-up method identified and quantified specific resource use, including personnel time and medical supplies, for both in-house and teleradiology services. We estimated capital costs using the bottom-up approach, valuing each item at replacement cost and annualizing it over its useful life (3–10 years for equipment and furniture; 25 years for building space) at a 3.5% discount rate. All costs were reported in 2023 United States Dollars, and we performed a one-way sensitivity analysis on discount-rate scenarios.

**Results:** In 2023, QECH conducted 4,467 CT scans, with 359 reported through the pilot teleradiology service. The total annual cost of operating the teleradiology service was US$88,915. Personnel costs, based on United Kingdom salary benchmarks, represented the largest component (US$69,207; 77.8%), followed by overheads (US$19,431; 21.9%), capital inputs for equipment (US$212; 0.2%), and building space (US$65; 0.1%). In contrast, the estimated annual cost of the existing in-house radiology reporting structure was US$9,902.76, comprising personnel costs of US$8,105 (81.8%), equipment-related capital costs of US$1,407 (14.2%), overheads of US$376 (3.8%), and building costs of US$13.8 (0.1%). Complete data on the number of scans interpreted through the in-house model were unavailable, limiting direct productivity comparisons between the two approaches. Sensitivity analyses varying discount rates did not substantially alter the findings.

**Conclusion:** Teleradiology at QECH entailed significant provider costs compared to conventional in-house CT reporting, but it facilitated access to specialist CT interpretation that would otherwise be unavailable in Malawi. Future cost-effectiveness studies are needed to determine whether the additional costs of teleradiology are justified by improvements in diagnostic timeliness, clinical outcomes, and health system performance.

## BACKGROUND

Since Wilhelm Conrad Röntgen discovered X-rays in 1895, medical imaging modalities such as X-rays, ultrasound, computed tomography (CT), magnetic resonance imaging (MRI), and nuclear medicine have become essential tools for diagnosis and treatment in modern healthcare systems (1–3). However, many low-resource economies still face significant challenges in providing adequate diagnostic services because of limited infrastructure, resource constraints, and a severe shortage of well-trained healthcare professionals (4). In Malawi, as in other low-resource settings, even when CT scanners and other imaging modalities are available at central or tertiary-level hospitals, a critical shortage of human resource remains to acquire and interpret images. As a result, the increasing demand for diagnostic imaging remains unmet, causing delays and errors in diagnosis and treatment that adversely impact patient outcomes (4,5).

Advances in digital radiology and telecommunications have spurred the development of teleradiology. Teleradiology allows transmission of images including X-rays, CT scans, and MRIs from the point of acquisition to remote expert radiologists for interpretation or consultation, either within the same country or across borders (6–8). Since its inception, teleradiology has made remarkable strides globally, particularly in high-resource settings such as the United States and Europe, driven by the widespread availability of high-bandwidth internet connectivity (9). The proliferation of teleradiology in high-resource regions, combined with its documented benefits, has ignited an increased interest in its applicability in developing nations (10,11). In resource-constrained settings, where radiologists are scarce and unevenly distributed, teleradiology presents a practical opportunity to extend specialist diagnostic expertise without requiring immediate large-scale expansion of the local specialist workforce.

Existing evidence suggests that teleradiology can improve patient outcomes and enhance healthcare delivery by expediting diagnosis through timely interpretations and promoting quality through subspecialist reviews (12,13). Studies from Low- and Middle-Income Countries (LMICs) report heightened productivity among radiologists, expanded geographical coverage, reduced report turnaround times, alleviation of the burden caused by workforce shortages, and reduced stress levels among radiologists as some advantages associated with teleradiology (14–16). Cloud-based picture archiving and communication systems (PACS) and radiology information systems (RIS), which facilitate image and patient data management, respectively, enable efficient transmission of imaging data and findings between teleradiologists and referring clinicians or hospitals (11,17–19).

Despite these well-documented benefits, the cost of implementing teleradiology services remains poorly understood, particularly in resource-constrained settings such as Malawi. Most literature on telemedicine in LMICs focuses on feasibility and clinical outcomes (20–22), with limited empirical data on cost or cost-effectiveness. As a result, health policymakers in low-resource settings lack adequate evidence to assess whether teleradiology services merit investment, how they compare, in monetary terms, to traditional care models, and how they can be implemented most cost-effectively within existing reporting infrastructure. This study provides a comprehensive cost analysis of a pilot teleradiology solution for CT scan reporting, compared to in-house reporting at Queen Elizabeth Central Hospital (QECH), a tertiary healthcare facility in Malawi.

### Country Context

Malawi is classified as a low-income country in Sub-Saharan Africa (SSA), with a gross domestic product (GDP) per capita of $602.3 (23) and an annual per capita health expenditure of approximately $46.6 (24). Malawi’s healthcare infrastructure comprises four provider types: public, private-for-profit, private-not-for-profit, and Non-Governmental Organizations (NGOs), with public facilities serving the majority of the population (25,26).

Public health services are constrained by chronic underfunding, with total health expenditure representing 8.8% of GDP and a substantial dependence on external donor financing, with donor expenditure on health accounting for >50% of total health expenditure (27). Additional challenges include limited health technologies (31) and severe shortages of healthcare professionals. About half the population also lives below the international poverty line of US$1.90 per day, exacerbating the impediments to accessing quality healthcare (28).

Recent reductions and uncertainties in external health financing have intensified concerns regarding the sustainability and resilience of healthcare delivery systems in many African countries, particularly those highly dependent on donor-supported health programmes (29). Notably, Malawi was identified as one of the most financially vulnerable health systems in the World Health Organization African Region, with an estimated health financing vulnerability score of 92%, reflecting its heavy reliance on external aid and limited domestic fiscal capacity to absorb funding shocks (29). As a result, Malawi’s health system continues to operate under severe resource constraints, which adversely affect the equitable distribution of essential healthcare services for its population of 22 million (30). In 2020, the World Bank estimated that Malawi had only 0.05 physicians per 1,000 individuals, far below the global average of 1.7 physicians per 1,000 people and the SSA average of 0.2 physicians per 1000 individuals (31). This shortage is particularly pronounced in specialized fields such as radiology, where only four qualified radiologists serve the country (32).

Malawi introduced CT services at the QECH’s Radiology Department in 2020 to boost specialist health service delivery, marking a significant step towards advanced diagnostic imaging capacity. However, CT services in Malawi face major challenges due to limited access to scan interpretation and reporting, driven by a critical shortage of specialist radiologists (33). With 1 radiologist serving 5.5 million individuals, public hospitals that offer CT services lack the capacity to interpret CT scans promptly in-house. As a result, timely interpretation of CT scans, which is vital for effective radiology services and high-quality patient care, remains suboptimal (34). These delays have been shown to have a detrimental impact on patient outcomes, contributing to chronic ill-health, elevated mortality rates, reduced economic productivity, increased out-of-pocket expenditures, and catastrophic healthcare costs for households seeking delayed or repeated care (35,36).

In response to these pressing challenges, Worldwide Radiology (WWR), a UK-based medical imaging NGO, was approached by QECH in 2022 to pilot a volunteer-based, cross-border teleradiology solution for CT scan reporting. This pilot was implemented in collaboration with the Radiology Department at QECH, the Radiology Postgraduate Training Programme at the Kamuzu University of Health Sciences (KUHeS), and the Diagnostic Imaging Steering Committee at the Malawi Liverpool Wellcome Research Programme (37). Through this solution, selected CT scans from patients at QECH are uploaded to a secure, cloud-based image sharing platform, known as Collective Minds Radiology (CMRAD, Sweden). In line with Malawi data protection regulations, all scans are pseudonymized during upload, accompanied by relevant clinical information. Remote reporters do not have access to patient-identifiable data. Scans are allocated to one of seven international volunteer radiologists, recruited and inducted by WWR, vetted by QECH senior management, and registered with the Medical council of Malawi. These experts, located in various time zones, provide remote interpretation of the scans, within 7 days, a much shorter turnaround time than was previously possible. Findings documented on the platform are matched back to individual patient data by dedicated QECH radiography staff, who then disseminate the final report. The image sharing platform also facilitates subspecialty second opinions for any complex cases reported by the local radiologists, and supports the educational development of postgraduate radiology trainees at KUHeS through targeted case discussions.

## METHODS

As part of a wider evaluation study of this cross-border teleradiology pilot, we conducted a cost analysis of teleradiology versus standard in-house CT imaging from the hospital provider’s perspective, over a one-year time horizon. All costs were analyzed in 2023 US dollars. We included all relevant direct and indirect cost components incurred by the hospital in delivering CT services with and without teleradiology. In line with standard definitions, direct costs, including personnel, equipment, and medical consumables, are those directly attributable to patient care (38). Conversely, indirect costs refer to shared resources, such as facility space and utilities (39).

## COSTING FRAMEWORK

Cost estimates were derived using a combination of top-down and bottom-up methods to ensure comprehensive and accurate cost estimation (37). We followed documented empirical guidance recommending both methods in tandem to capture all relevant costs and improve accuracy (40,41). Bottom-up costing is a micro-level method in which costs are quantified based on specific resource utilization directly associated with providing diagnostic services. The top-down costing approach, by contrast, is a macro-level method used to allocate overhead costs, including equipment, utilities such as electricity and water, and administrative expenses (39). These costs are proportionately distributed based on their utilization by the radiology and teleradiology services (41–43).

## COST COMPONENTS

The total annual cost for each CT service and reporting modality was estimated using the following identity:

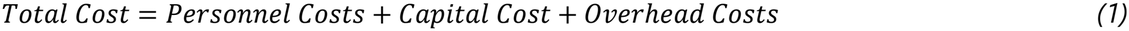

### Start-up costs

We assessed the initial training costs for the in-house radiology department after implementing the CT scan machine, using administrative records from the finance department. In the context of teleradiology, the start-up costs encompassed the costs associated with onboarding and management of remote volunteers and program training.

### Capital costs

We identified all capital inputs used in delivering CT scanning and reporting services, including medical equipment, furniture, electronics, and facility space. A detailed inventory of equipment, including the type and number of equipment, was compiled through direct observation in the CT department, and through an account of operational requirements and equipment needs for the remote reporting team. For each item, we estimated an annualized cost using its useful life (ranging from 3 to 10 years, depending on the equipment) and a 3.5% discount rate to reflect the opportunity cost of capital.

For the building space, we measured the floor area allocated to the CT department, the office space designated for the CT department, and the home office space for WWR volunteers in square meters. We obtained valuations to ascertain replacement costs per square meter from a registered consultant chartered quantity surveyor, who provided independent estimates based on prevailing construction costs for comparable healthcare infrastructure in Malawi and the United Kingdom (UK). Building space was discounted based on 25 useful life years. The Equivalent Annual Cost of Capital was calculated using a discount rate of 3.5%.

The equivalent annual total cost of capital was obtained by equation 2:

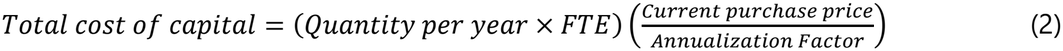

where FTE represents the full-time equivalent (FTE) proportion of staff time allocated to CT reporting services, and the annualization factor is a coefficient used to convert the upfront cost of a capital item into an equivalent annual cost over its useful life while accounting for the time value of money through discounting.

### Recurrent costs

#### Staffing

We obtained data on the staffing of the CT department for in-house services at QECH and any personnel supporting teleradiology from WWR. Using the Malawi government health worker salary scales, we calculated the annual cost for each staff cadre at QECH. We calculated direct staff costs as FTE based on the time allocated to providing CT services. For teleradiology, although the pilot service at QECH is supported by international volunteer radiologists who donate their time pro bono, this cost analysis assigned an economic value to their input by applying monetary costs based on UK teleradiologist salary benchmarks. This approach does not reflect actual hospital expenditures but rather estimates the opportunity cost of specialist reporting time to capture the full economic value of resources required to sustain the service. As such, while the personnel costs reported in this study do not represent real budgetary outflows, they estimate what it would cost to replace volunteer contributions with paid staff. This standardized valuation captures the full economic burden of delivering the service and helps policymakers assess the intervention’s sustainability and replicability under different staffing models, including scenarios where volunteers must be replaced or sourced from regions with varying wage structures.

#### Consumables

To determine the aggregate costs of medical supplies, we obtained data on medical supply use from the CT department and the associated costs from the QECH finance department. The total expenditure for medical supplies was calculated by multiplying the quantity of items used by their respective unit prices. Unit costs for supplies were extracted from the hospital’s procurement documentation. Total variable costs were estimated by multiplying resource usage in quantity by the unit cost of the respective resource.

#### Overhead Costs

Shared indirect overhead costs including water and electricity were apportioned to the CT department based on its relative share of total hospital service volume, using the number of CT visits as a proportion of total outpatient visits and inpatient days in 2023/2024. This method, grounded in standard hospital costing practices, assumes that overhead resource consumption is broadly aligned with patient service activity. We also collected data on CT scanner maintenance costs. Financial expenditure data were sourced from the hospital’s finance department, and patient volume data from the hospital’s Health Management Information System (HMIS) records.

#### Other operational costs

We collected data on additional recurrent expenses related to system functionality. These included costs for the online image sharing platform, that is, the Collective Minds Radiology (CMRAD) system fees, subscription fees for communication tools such as a dedicated Zoom™ account for case discussions and team meetings, internet bandwidth charges to transmit and receiving images and reports, and regulatory fees; annual practitioner registration fees remitted to the Medical Council of Malawi for the volunteer teleradiologists. Table 1 summarizes the cost variables used in the analysis.

**Table 1:** Cost Variables, Units, Data Sources, and Assumptions Used in the Cost Analysis.

| **Category** | **Variable** | **Unit of Measurement** | **Data Source** | **Notes/Assumptions** |
|---|---|---|---|---|
| **Personnel Costs** | Radiologist, radiographer, resident radiologist, support staff, volunteer radiologists, and project management personnel | Annual salary per full-time equivalent (FTE) for in-house or hourly professional rate for WWR volunteers | QECH finances payroll records based on government salary scales and WWR payroll records | Direct staff costs were calculated based on estimated FTE contributions and weekly time allocation toward CT reporting and teleradiology activities. Volunteer radiologist time was economically valued using UK salary benchmarks to estimate opportunity costs.<br>Cost estimations included 3 radiographers, 1 radiography technician, 4 NMT staff, 1 clerk, 2 cleaners, 1 specialist radiologist, 4 resident radiologists for in-house scan and reporting costs. For WWR, 1 radiographer-project manager, 6 volunteer radiologists, and 1 expert project lead radiologist. |
| **Consumables** | CT consumables (contrast media, syringes, gloves, gauze, sanitizer, connector T-tubes) | Unit purchase price | CT department procurement records and QECH finance department records | Included consumables used during CT imaging procedures.<br>Total annual consumable expenditure was estimated by multiplying quantities utilized by unit procurement prices. |
| **Overheads** | Internet costs | Monthly expenditure | WWR finance records and in-house replacement cost estimates | Included internet services required for image transfer, communication, and remote reporting. |
|  | CMRAD subscription | Annual subscription fee | WWR administrative and finance records | Included software licensing and image management platform costs used for teleradiology reporting. |
|  | WWR operational and administrative costs | Annual expenditure | WWR administrative and finance records | Included Zoom™ subscription fees for meetings, onboarding and coordination of volunteer radiologists, application fee and annual practitioner fees to the Medical Council of Malawi. |
|  | Utility costs (electricity and water) | Annual departmental expenditure | QECH finance department and HMIS records | Utility costs were apportioned using a top-down allocation approach based on CT service utilization.<br>Allocation was estimated using the proportion of CT visits relative to total hospital outpatient visits and inpatient service volumes for the 2023/2024 period. |
|  | CT scanner maintenance | Annual maintenance expenditure | QECH finance department records | Included annual servicing, repairs, and maintenance expenditures for CT machine. |
| **Capital Costs** | CT scanner equipment | Replacement cost | QECH finance department records | Capital costs were annualized using a 3.5% discount rate and estimated useful life (10 years) of the equipment. |
|  | Computers/workstations | Unit replacement cost | QECH finance department records | Included workstations and reporting computers used for image interpretation and communication. 3 useful life years |
|  | Office furniture | Unit replacement cost | QECH finance department records | Included desks, chairs, and office fittings used within the scanning and reporting environment.<br>Costs were annualized using a 3.5% discount rate and estimated useful life (5 years) of the furniture. |
|  | Building and office space | Cost per square meter | Infrastructure valuation estimates | Floor area measurements were obtained through direct measurement of CT department rooms and office spaces allocated to QECH and WWR teleradiology activities.<br>Building costs were estimated using replacement cost and annualized over a 25-year useful life. |
| **Economic Parameters** | Exchange Rate | Average annual exchange rate for 2023 | World Bank World Development Indicators | Costs collected in Malawi Kwacha and British Pound Sterling were converted to constant 2023 United States Dollars using the average annual exchange rates for the costing year |
|  | GDP Deflator | Annual inflation adjustment factor | World Bank World Development Indicators | Used to adjust historical cost data to constant 2023 United States Dollars for comparability across cost inputs and reporting periods |
|  | Discount rate | Percentage (%) | Economic evaluation guidelines | One-way sensitivity analysis varied the discount rate between 3.5% and 5% to assess uncertainty in annualized capital costs. |
| **Output Measures** | CT scans interpreted via teleradiology | Number of scans | WWR reporting records | A total of 359 CT scans were interpreted through the teleradiology platform in 2023. |
|  | In-house reported scans | Number of scans | QECH radiology department records | Utilization data for reported in-house scans were unavailable.<br>However, the department provided an unverified, self-reported estimate of approximately 35 cases per week, based on retrospective recall. |

*Note: Personnel costs were estimated using full-time equivalent (FTE) allocation method. Shared overhead costs were apportioned using a top-down patient-utilization approach based on CT service activity. Capital costs were annualized using a 3.5% discount rate. QECH = Queen Elizabeth Central Hospital; WWR = Worldwide Radiology; CMRAD = Collective Minds Radiology, HMIS=Health Management Information System.*

## SENSITIVITY ANALYSIS

We conducted a one-way sensitivity analysis to assess uncertainty in our study (44). The variable examined was the discount rate, given the varying recommendations in costing studies (45). We varied the discount rate between 3.5% and 5%, consistent with recommendations for the use of alternative discount rates in for LMICs.

## ETHICAL CONSIDERATION

Ethics approval for the study was received from the College of Medicine Research Ethics Committee (COMREC), now known as KUHeS Research Ethics Committee (KUREC), protocol number P.01/24-0512. QECH management and Worldwide Radiology gave access to their financial, administrative, and service records, and QECH permitted observation of the CT department. We obtained economic parameters from publicly available sources. The study involved no patients or individual participants and used only aggregated, non-identifiable data, so individual informed consent was not required.

## RESULTS

### Scan Costs

The total annual cost of operating the CT scanning service at QECH was $552,751.07, approximately $124 per scan. These estimates, summarized in Figure 1, indicate all resources required for image acquisition, including personnel, consumables, overheads, and capital inputs.

**Figure 1:**
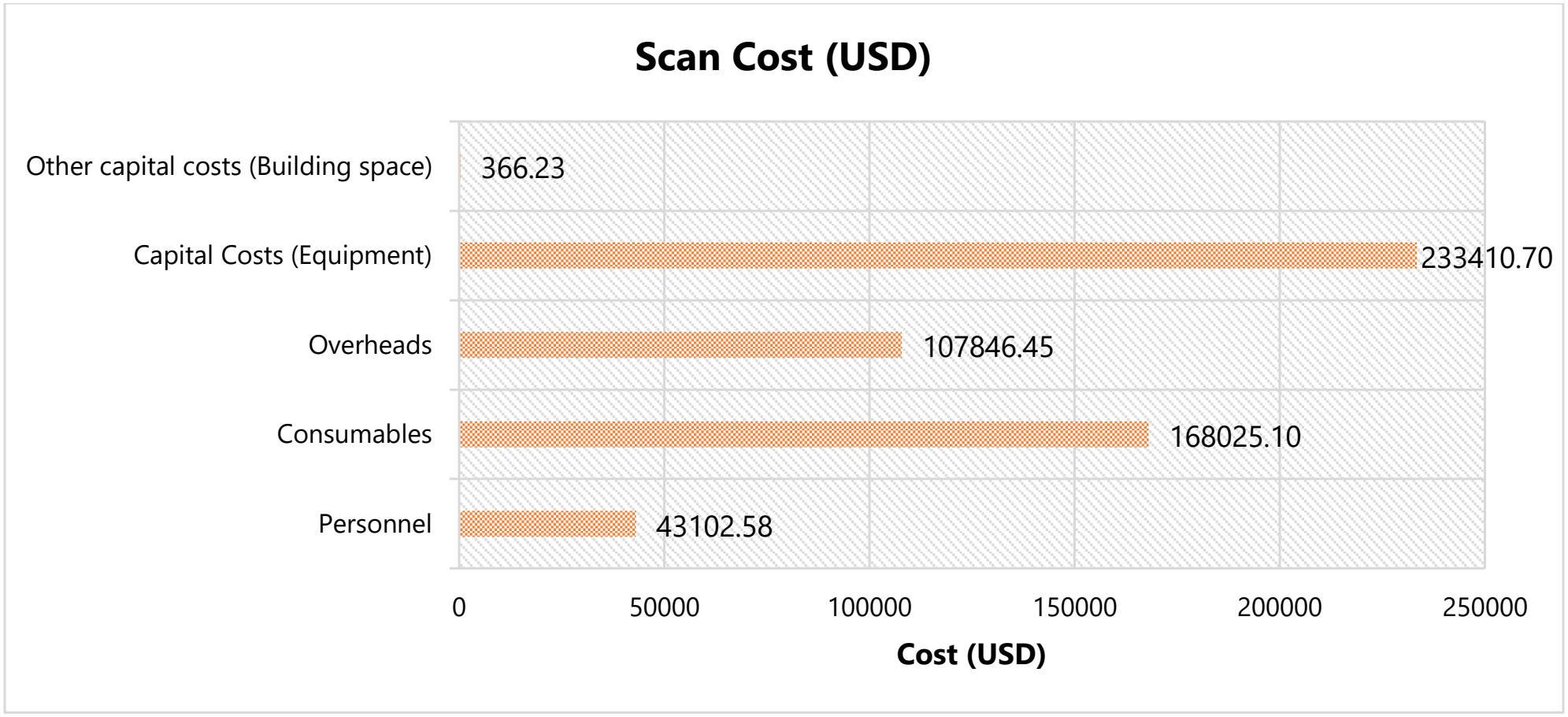
Scan Costs (QECH Conducted 4467 CT Scans in 2023)

### Reporting Costs

Figure 2 details the annual costs associated with the CT reporting service. The total teleradiology and in-house reporting costs in 2023 were $88,915.06 (approximately $248 per scan report) and $9,902.76 respectively, comprising personnel, overheads, internet connectivity, and capital inputs. Personnel costs accounted for the majority share in both models. The teleradiology personel component comprised one radiographer-project manager, six volunteer radiologists and one expert radiologist. While the in-house radiology model relied on a smaller staffing structure available at QECH comprising four radiology residents and one specialist radiologist. Other staff involved primarily in image acquisition were included within the broader CT scanning costs presented in Figure 1. These figures represent the additional resource requirements to ensure timely, specialist CT interpretation in a setting with minimal on-site radiologist capacity. Varying the discount rate from 3.5% to 5% did not substantially alter these reporting costs (Figure 3).

**Figure 2:**
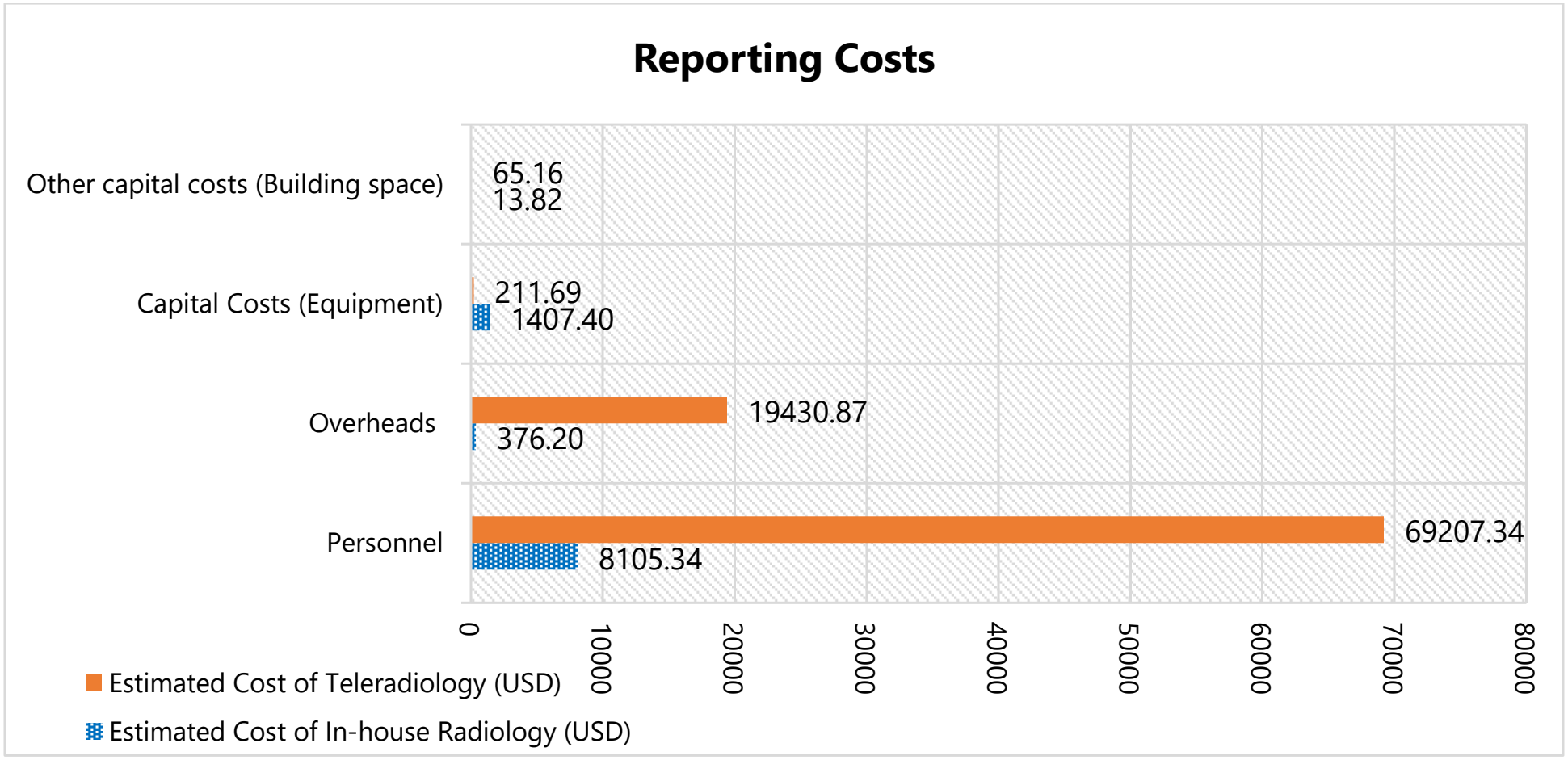
Reporting Costs Associated with In-House Radiology and Teleradiology.

## SENSITIVITY ANALYSIS

**Figure 3:**
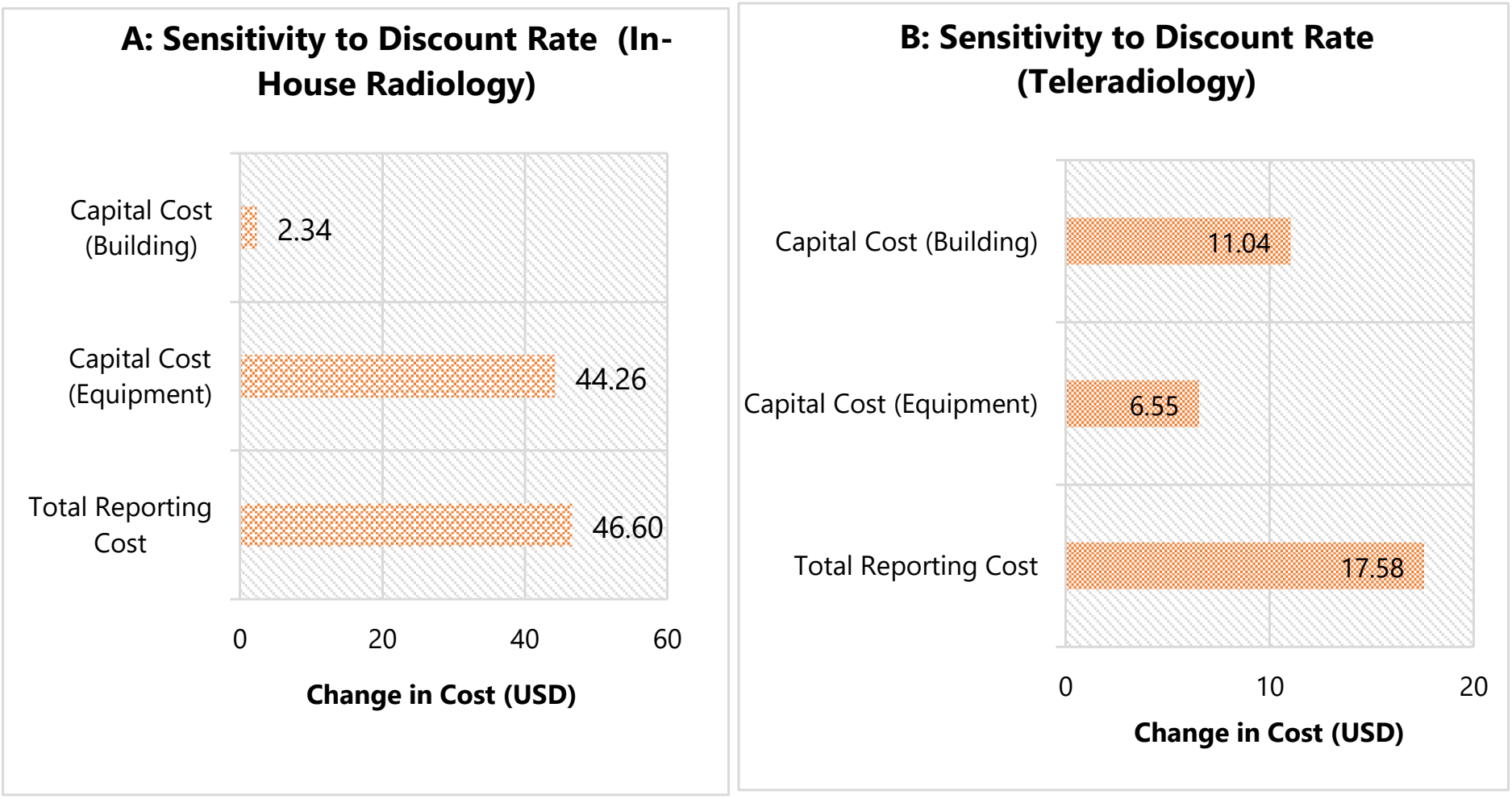
One-way sensitivity analysis examining the effect of varying the discount rate (3.5%–5%) on total reporting costs for in-house radiology and teleradiology.

## DISCUSSION

This study contributes to the limited evidence base on the economic implications of implementing teleradiology services in low-resource settings, where diagnostic capacity remains constrained by chronic shortages of specialist radiologists and limited health system resources. We estimated the total annual cost of implementing a cross-border teleradiology service vis-à-vis existing in-house CT scan reporting at QECH in Malawi. We applied UK salary benchmarks for this study, as UK-accredited volunteer Radiologists delivered the pilot. To our knowledge, this study provides one of the few empirical estimates of the provider-side economic resources required to implement and sustain a cross-border teleradiology service in a low-income setting. Although the two reporting models are not directly comparable, because of differences in staffing, wage valuation and the number of scans reported, the WWR service offers an opportunity for timely interpretation of scans in settings with limited capacity, which could improve health outcomes

To sustain timely specialist reporting, its resource requirements must be understood. In both reporting models, the cost structure was dominated by personnel costs, followed by capital and overhead costs. This matters for Malawi, because the main constraint is the severe shortage of radiologists to read CT scans not imaging equipment. Low capital costs should not suggest that technology alone can close the reporting gap. Teleradiology’s value lies in linking existing imaging capacity to scarce specialist expertise. The absolute personnel cost of the teleradiology service substantially exceeded that of the current in-house model, reflecting the scarcity and high opportunity cost of the specialist radiology expertise required to sustain timely CT reporting. Although evidence from other low-resource settings remains limited, it suggests that teleradiology costs and economic viability are context-dependent. A Kenyan study of a multi-hospital teleradiology implementation reported relatively low total system costs for a network processing CT and MRI examinations across multiple facilities, concluding that teleradiology could be implemented as a scalable and cost-efficient solution in resource-constrained environments (46). In contrast, a South African evaluation highlighted teleradiology’s role in addressing workforce shortages and improving access to specialist diagnostic services, although unit costs exceeded measured benefits (47). Despite its higher provider-side costs in our study, teleradiology addressed a critical constraint in service delivery by expanding access to specialist reporting within a severely resource-constrained health system. The economic significance of these findings therefore depends not only on the costs incurred, but also on the counterfactual availability of specialist reporting. A one-way sensitivity analysis varying the discount rate from 3.5% to 5% showed that total reporting and capital costs are modestly sensitive to discounting assumptions, with heterogeneous effects across service delivery models.

Notably, if similar services were staffed by volunteers from lower-wage regions or delivered through locally contracted private radiology reporting services, the provider’s actual cost per report could differ substantially. At the time of the study, the department had only one qualified radiologist and four radiology residents, covering all radiology services for QECH, a major tertiary hospital. Given this workload, an estimated 35 CT scans per week were formally reported within required turnaround times, with the remainder reviewed only by referring clinicians or not reported. This equates to approximately 1,820 CT scan reports being provided annually for the total in-house cost, equating to a fee per report of approximately $5. This aligns with telereporting rates from providers in low-wage regions such as India, at $5-6 per report (48). Consequently, the reported teleradiology costs should be interpreted as an upper-bound estimate of the resources required to sustain the service rather than a universal estimate applicable across alternative staffing models.

Interpreting these findings requires contextual understanding. QECH and similar hospitals in low-income settings often lack sufficient radiologists (49). In practice, a fully staffed in-house service may not be feasible; many CT scans go unreported, or patients face long delays waiting for specialist interpretation (22,50). Evidence from a multinational pilot survey conducted across six continents revealed the scale of this challenge, with radiology reporting backlogs evident in 68% of participating facilities (50). Notably, prolonged reporting delays persisted beyond six months in 20% of facilities for brain/head CT examinations, 23% for chest CT examinations, and 32% for chest radiographs. In this context, teleradiology fills a critical gap by enabling remote experts to report scans that might otherwise go unreported, albeit at a higher direct cost to the hospital. Delays and unreported scans not only harm patient experience and outcomes, but also affect the health system economically (51,52).

Beyond the limited number of published economic evaluations, evidence from low-income settings has largely focused on the clinical impact of teleradiology rather than its costs. In similar resource-limited environments, teleradiology projects have often been piloted for their clinical impact rather than their economics (14,22). For instance, a study in Ethiopia reported significant reductions in patient wait times and improved satisfaction after implementing a national teleradiology network, but explicitly called for further research into economic feasibility (22). In addition, a Médecins Sans Frontières project in the Democratic Republic of Congo demonstrated that implementing digital X-ray with cross-border, volunteer-based teleradiology improved patient diagnoses and treatment plans, preventing unnecessary procedures and transfers, and while it did not report a detailed cost breakdown, it implied that the benefits of teleradiology for X-ray interpretation can translate into downstream cost savings such as avoided surgeries and more appropriate use of medications (10). This suggests that even if direct hospital expenditures increase with teleradiology, broader health system and societal costs may decrease because care becomes more efficient.

Unlike low-income settings, high-income countries have conducted more frequent cost analyses of teleradiology, often in contexts of outsourcing after-hours image reads or teleconsultations between hospitals. These studies provide useful parallels and contrasts to QECH’s experience. A detailed cost analysis at a mid-sized university hospital in Germany, for example, revealed a complex cost structure for providing teleradiology services, with personnel expenses accounting for up to 68% of total costs (53). This aligns with the QECH finding that human resources constituted the largest share of costs, indicating that labor is the dominant cost driver of teleradiology across contexts. Furthermore, the German study emphasized identifying break-even points and appropriate pricing for teleradiology work to ensure cost-effectiveness. This emphasis applies mainly to high-income contexts where hospitals often bill for teleradiology services or outsource reads; ensuring the reimbursement covers the true cost is critical for sustainability. In our low-income context, the question of break-even can be viewed differently; it is not about pricing services to external clients, but rather about whether the health benefits justify the provider’s investment.

Furthermore, it is also instructive to consider why few low-income settings have published cost data on teleradiology. Teleradiology in Africa to date has often been limited to donor-funded pilot programs, and many have struggled to scale up or sustain once initial grants ended (11). A recent review of teleradiology in Africa noted that despite proven clinical benefits, expansion remains hampered by infrastructure limitations and resource constraints including lack of reliable connectivity, shortage of trained personnel, and absence of integrated PACS networks (11). Inadequate budgets for maintaining equipment, software, and network connectivity have also led some early telemedicine initiatives to falter. For example, South Africa’s national telemedicine program, launched in the late 1990s, faced serious challenges in long-term financing and technical support. In its first year, 28 pilot telemedicine sites were established for teleradiology and other services, but utilization remained low; only about 10% of X-rays at pilot sites were selected for reporting via teleradiology, calling into question the system’s cost-effectiveness (54).

This study, by quantifying the costs of a functional teleradiology service for cross-border CT scan reporting in Malawi, provides much-needed data for hospitals in similar settings to benchmark the financial requirements of teleradiology for reporting complex imaging investigations such as CT, MRI, and nuclear medicine scans, and to plan for sustainability. By comparing our results with global findings, we see a common theme where upfront investments and sufficient scale are key to making teleradiology viable, whether in a high income country’s hospital or a low income one. The difference is that in low income places like Malawi, the alternative to teleradiology is either no specialist CT or MRI imaging services at all, or adaptation to locally available, more affordable diagnostic tests, such as ultrasound and X-rays, accepting inevitable compromises in diagnostic capabilities. This restructures the policy discussion from one focused narrowly on cost minimization to one centred on value for money and equitable access to specialist diagnostic services under conditions of scarcity. In such contexts, even if teleradiology requires ongoing subsidies or higher provider costs, it may be justified by the lives improved or saved and the expensive complications averted. A limitation of this study is the lack of available data on the number of CT scans reported by in-house radiologists and the turnaround times.

## FUTURE RESEARCH AND DIRECTIONS

This study opens several avenues for future investigation. A top priority is to conduct a comprehensive cost-effectiveness analysis of the teleradiology intervention. Now that we have cost data, the next step is to link those costs to patient outcomes, including diagnostic accuracy, treatment timeliness, and morbidity and mortality, stratified by each CT scan use case, to calculate metrics such as cost per life saved, cost per quality-adjusted life year (QALY) gained, or disability-adjusted life years (DALYs) averted. Such an analysis would help determine whether the additional cost of teleradiology versus scanning without expert reporting yields proportional health gains, and, if so, in which CT scan use cases. Another important direction is to explore scaling models for teleradiology in low-resource environments. The QECH program is a single-hospital solution; future research could simulate or pilot a national teleradiology service that connects multiple hospitals to a central hub of radiologists, both Malawian and international, and assess whether economies of scale would make teleradiology more cost-efficient or, conversely, introduce new costs, such as the need for more full-time coordinators and data security investments. With the rapid development of AI-enabled image interpretation, cost-effectiveness studies could also model various combinations of local, remote, and AI-enabled interpretation of scans. Evaluating the cost and feasibility of these models can guide policymakers on how best to invest.

## CONCLUSION

This study quantifies the costs of providing teleradiology services in a severely resource-constrained health system. In Malawi, where radiologist availability is extremely limited, these costs represent the economic value of accessing expertise that is otherwise largely unavailable within the public health system. The central policy question is therefore not cost minimization per se, but allocative efficiency to ensure that limited resources are directed toward diagnostic services where specialist interpretation generates sufficient marginal value to justify investment.

As low-income countries expand access to advanced imaging, sustainability will depend on aligning investments in imaging infrastructure with investment in access to specialist reporting capacity.

## Data Availability

The economic parameters used in this study, including exchange rates and GDP deflators, are publicly available from the World Bank World Development Indicators (https://databank.worldbank.org/source/world-development-indicators). The hospital and Worldwide Radiology cost records that support the findings are available from the corresponding author on reasonable request. This article presents all data analyses.

## LIST OF ABBREVIATIONS

AI: Artificial Intelligence
COMREC: College of Medicine Research Ethics Committee
CMRAD: Collective Minds Radiology
CT: Computed Tomography
DALY: Disability-adjusted life year
FTE: Full-time equivalent
GDP: Gross domestic product
HMIS: Health Management Information System
KUHeS: Kamuzu University of Health Sciences
LMICs: Low- and middle-income countries
MRI: Magnetic resonance imaging
NGO: Non-governmental organization
NMT: Nurse midwife technician
PACS: Picture archiving and communication system
QALY: Quality-adjusted life year
RIS: Radiology information system
WHO: World Health Organization
WWR: Worldwide Radiology

## Declarations

### Ethics approval and consent to participate

This cost analysis formed part of a wider evaluation of the cross-border teleradiology pilot at QECH. The College of Medicine Research Ethics Committee (COMREC), now known as KUHeS Research Ethics Committee (KUREC), approved the study (protocol P.01/24-0512). QECH management and Worldwide Radiology gave access to their financial, administrative, and service records, and QECH permitted observation of the CT department. We obtained economic parameters from publicly available sources. The study involved no patients or individual participants and used only aggregated, non-identifiable data, so individual informed consent was not required.

### Consent for publication

Not Applicable

### Competing interests

EJ is the Director of WWR, the organisation that facilitated the teleradiology pilot evaluated in this study and co-Chair of the Diagnostic Imaging Steering Committee at the Malawi Liverpool Wellcome Research Programme. However, she did not influence the views contained in this paper. The other authors declare that they have no competing interests.

### Funding

This study was part-funded by the Radiology budget of the Malawi Liverpool Wellcome Research Programme core grant, which supports radiology research and the related radiology infrastructure at QECH and KUHES. The budget supported PNM, MSC, KS, EJ, the teleradiology infrastructure, and staff time at QECH and WWR for image upload and report coordination. All volunteer management, including Medical Council Malawi licensing, was funded from WWR unrestricted core budget. The funders (Wellcome Trust and WWR donors) had no role in the design of the study, data collection, analysis, interpretation of the results, or writing of the manuscript.

### Authors’ contributions

PNM contributed to data collection, analysis, and interpretation of the data, and drafted the manuscript. LGN, as senior health economist, contributed to the conception and design of the study, data collection, analysis and interpretation of the data, and critically revised the manuscript. KS contributed to data collection and critically reviewed the manuscript. MSC contributed to the conception and design of the study and the interpretation of the data, and critically reviewed the manuscript. EJ contributed to the conception and design of the study, analysis and interpretation of the data, and made a major contribution to writing the manuscript. All authors read and approved the final manuscript.

## Acknowledgements

The authors thank the staff of the CT, finance, and HMIS departments at Queen Elizabeth Central Hospital and the Worldwide Radiology team for providing cost and service data.

## Notes

### Author Declarations

Ethics approval for the study was received from the College of Medicine Research Ethics Committee (COMREC), now known as KUHeS Research Ethics Committee (KUREC), protocol number P.01/24-0512.

